# “We need academia and we need the communities in the villages” Perspectives on planetary health research, education and action from Eastern African universities

**DOI:** 10.64898/2026.12.15.26370543

**Authors:** Florian Ebertsch, Janeth Peter, Violeth Mtenji, Melvine Anyango Otieno, Diana Bii, Innocent Tairo, Sandra Parisi, Franziska Satzinger, Jennifer Cole, Elias C. Nyanza, Anne Simmenroth, Eva-Maria Schwienhorst-Stich

**Affiliations:** Department of General Practice, University Hospital, Wuerzburg, Bavaria, Germany; School of Environmental Sciences and Natural Resource Management, University of Eldoret, Eldoret, Uasin Gishu County, Kenya; Planetary Health Eastern Africa Hub, Eldoret, Uasin Gishu County, Kenya; Institute for Medical Epidemiology, Biometrics and Informatics, Martin Luther University Halle-Wittenberg, Halle (Saale), Sachsen-Anhalt, Germany; Department of Community Medicine, Environmental and Occupational Health, Catholic University of Health and Allied Sciences, Mwanza, Mwanza Region, Tanzania; Department of Health Studies, Royal Holloway, University of London, Egham, Surrey TW20 0EX, United Kingdom; Department of Health Sciences, Fulda University of Applied Sciences, Hessen, Germany

## Abstract

Eastern Africa is disproportionately affected by planetary health impacts (i.e. impacts by climate change and environmental degradation), yet planetary health scholarship and frameworks remain dominated by perspectives from a small number of non-African countries. As African universities increasingly engage with planetary health, the priorities of local academic stakeholders remain underexplored.

We therefore explored priorities for planetary health research, education and action from the perspectives of academic stakeholders mainly from Tanzania and Kenya. We conducted 26 semi-structured, in-depth interviews with students, educators, health professionals and researchers from universities, planetary health networks and partnership projects and analysed the data thematically.

Participants positioned universities as central to advancing planetary health education, research and action, particularly through workshops, curriculum development, capacity building and student-led initiatives. Members of communities described as rural and marginalised were also seen as key to planetary health, while approaches to their involvement emerging in the interviews ranged from hierarchical to community-centring. We argue that these hierarchies reflect the coloniality of knowledge embedded in Eastern African universities and, alongside the predominantly academic orientation of planetary health, risk reproducing Western epistemological dominance and marginalising community knowledge. At the same time, participants articulated community-centred and participatory approaches that have the potential to challenge these very hierarchies. Planetary health research, education and action in Eastern Africa therefore require investment in university-based education and research alongside deliberate efforts to advance decoloniality, epistemological diversity and community-led approaches.

## Introduction

Eastern Africa is a region of particular importance for planetary health, which can be defined as a “solutions-oriented, transdisciplinary field and social movement focused on analysing and addressing the impacts of human disruptions to Earth’s natural systems on human health and all life on Earth” [1]: the region is strongly affected by the “triple planetary crisis” [2] of climate change, biodiversity loss and pollution, with diverse corresponding impacts on health [3], among others mediated by loss of livelihood, displacement, increase in vector-borne diseases, food insecurity, and loss of access to clean water [4]. Weakened healthcare systems, infrastructure, and limited resources for adaptation lead to a disproportionate burden of climate- and environment-related ill health [5,6].

The Rockefeller Foundation’s 2015 report on planetary health and the 2016 founding of the US-based Planetary Health Alliance (PHA) spurred a world-wide rise in initiatives, scientific publications and conferences pertaining to planetary health [7,8]. This global dynamic is also reflected in Eastern Africa, where initiatives have formed to work at the interface of climate change, environmental change and health [5]. Among the most well-known are organisations such as the Planetary Health Eastern African Hub (PHEAH) affiliated with the US-based PHA, and international university partnership projects such as Strengthening One and Planetary Health in Eastern Africa (SOPHEA), which conducts concrete action, educational initiatives and research projects on planetary health across Eastern Africa. Simultaneously, many Eastern African institutions aim to foster education for planetary health at their institutions in the near future [9].

To guide planetary health education, research and transformative initiatives, the PHA has developed a framework for planetary health education (2021) and a Roadmap and Action Plan (2024) [1,10]. Several studies on priorities for planetary health education among academics have accompanied the rising interest in and advocacy for planetary health globally. These include the formulation of characteristics of high-quality planetary health education informed by German academics [11] as well as the identification of priorities for specific student bodies, such as medical students [12] at German universities or among nursing students in the United States [13]. The majority of studies come from Europe, UK, Northern America and Australia and leave out perspectives from other highly affected continents, particularly African countries [14]. This gap in planetary health literature, particularly regarding African countries [15], perpetuates power imbalances and an overrepresentation of Northern perspectives [16].

In the PHA’s frameworks and in academic discussions around planetary health, academic stakeholders such as researchers, educators and students, as producers and transmitters of knowledge, can be seen as key agents in the transformative change needed to face the planetary health challenges [1,17].

Against this background, the initial specific objective of this study was the exploration of priorities and options for action for planetary health research, education and activism in Eastern Africa from the perspective of academic stakeholders in the region. During the process of qualitative analysis, we identified power dynamics between academic stakeholders and Eastern African communities as relevant aspects to be further explored, given the hierarchisation of knowledge in African higher education rooted in coloniality of knowledge [18].

This paper therefore foregrounds the participants’ priorities for planetary health promotion within and beyond academia in Eastern Africa, the power dynamics shaping the relationship between academic institutions and communities in the context of planetary health, and the resulting implications for planetary health scholarship in Eastern Africa.

## Methods and Materials

### Study setting and design

A qualitative, cross-sectional study design using semi-structured, in-depth interviews with key informants was chosen for this study.

The study was conducted as part of the SOPHEA project, a collaborative, Sustainable Development Goals partnership project funded 2022-2025 by the German Federal Ministry for Economic Cooperation and Development (BMZ) through the German Academic Exchange Service (DAAD). The aim of the three partners - Catholic University of Health and Allied Sciences (CUHAS) in Mwanza, Tanzania, University of Eldoret, Kenya and University of Würzburg, Germany - was to strengthen planetary health in the region through community action, education and research projects. The SOPHEA project itself grew out of a longstanding and trusting working relationship between the cities of Mwanza and Würzburg, together with a close cooperation with the PHEAH, whose founder is based at University of Eldoret. The research question evolved from discussions between members of the SOPHEA project team from Tanzania, Kenya and Germany.

A semi-structured interview guide (S1) was developed by the research team and piloted with a member of the PHEAH and a Tanzanian student. It covered (1) personal experiences with planetary health, (2) perceived connections between climate change, environment and health in the region, and (3) priorities and options for action for planetary health in research, education and action in open ended questions.

Consolidated Criteria for Reporting Qualitative Research [19] were consulted to comply with quality standards in qualitative research (S2).

### Study population and recruitment

The study population comprised researchers, educators, students and health professionals engaged in or with experiences in research, education and activism related to planetary health topics in Eastern Africa from work or activism in the networks named below.

The first author, FE, used personal contacts from the SOPHEA project for initial purposive sampling at CUHAS, Mwanza. A student exchange between University of Eldoret and CUHAS and an international conference at CUHAS during the time of data collection provided opportunities to recruit and interview participants affiliated with other Eastern African universities. Additionally, invitations to participate (S3) were circulated among the following groups and networks via email and through direct contact to members of the groups and networks.

- Colleagues in the SOPHEA project including members of the project’s international scientific advisory board
- Student leaders of the Planetary Health Campus Ambassador program in Eastern Africa
- Students from planetary health clubs at University of Eldoret and CUHAS
- The PHEAH
- The CHANCE network (Climate-Health Africa Network for Collaboration and Engagement)

• Participants of the 14^th^ CUHAS Annual International Scientific Conference in Mwanza, 13-14^th^ November 2024, under the theme “One Health and Global Health Security“

To best represent the regional priorities, we conducted snowball sampling alongside purposive sampling, enabling the identification of interviewees beyond the overarching networks and groups of SOPHEA, the PHEAH and the planetary health clubs. This led, for instance, to the inclusion of a U.S. researcher with experience in the Turkana region of Kenya, the only researcher from a non-African country included in our study.

An invitation letter (S3), the consent form (S4) and a document to collect sociodemographic data (S5) were handed to the participants personally or sent via e-mail or WhatsApp.

### Data collection and analysis

A preliminary period of field engagement began in October 2024, recruitment of participants and the data collection took place from 18/12/2024 to 30/01/2025 in person at CUHAS in Mwanza, Tanzania, as well as online via the Zoom® video conference software (four online interviews).

All interviews were conducted by FE, advised by EM-SS, ECN, FS and JC. A Tanzanian (IT) or Kenyan (DB) co-interviewer participated in 24 (out of the 26) interviews to take notes and support the conversation in case of barriers in language or understanding. FE conducted two interviews in the absence of the co-interviewer (who was unavailable) upon confirming the interviewees’ English proficiency and interest in participating, nonetheless. Following each interview, both interviewers reflected on the contents and discussed their understandings and perceptions of what was said. Additionally, sociodemographic data (age, gender, marital status, country of origin, educational status, professional background and occupation) were collected. Furthermore, we asked about qualifications or experiences considered relevant for the interviewees’ planetary health expertise.

The interviews were audio-recorded with a recording device not connected to the internet and subsequently manually transcribed verbatim on a second device. The transcripts were anonymised and audio files deleted after transcription; retained data were stored on a password-protected computer.

Following the completion of 12, 18 and 26 interviews, respectively, FE reported to the research team about the main topics identified from the interviews. After 20 interviews had been conducted, few new topics were observed, and by the 26th interview, the team was comfortable that data saturation had been achieved. A variety of perspectives were represented in the data, from respondents who varied in age, professions and backgrounds. Thematic analysis was conducted following Braun and Clarke’s approach [20], using the software MAX-QDA2020®. The analysis was conducted by a team of the researchers FE (German), VM (Tanzanian residing in Germany) and JP (Tanzanian). After familiarisation with the data all transcripts were coded by the first author and second-coded by either JP or VM. Under supervision of FS, JC and EM-SS, FE, VM and JP compared and discussed coding in detail. The codes were first broadly framed into the areas research, education and action. Since these areas overlapped considerably, overarching themes were formed inductively. The first themes were developed by FE, and then iteratively discussed and refined with VM and JP. The refined themes were then discussed with the whole research team. This first round of thematic analysis focused on the semantic level [20] (i.e. the explicit meaning) of the data. The results of this iteration are presented in S6. During this coding process, we identified power hierarchies between communities and academics that were not necessarily captured through a focus on the semantic level alone. To avoid leaving these power relations unexamined, FE conducted a second iteration of coding at the latent level [20], i.e. with a focus on the underlying assumptions through which these hierarchies are expressed in the interview data. This reading was informed by Ndlovu-Gatsheni’s concept of the coloniality of knowledge [18].

### Theoretical framework and positionality

This study is situated in an academic context in Eastern Africa, a context in which, as Zimbabwean historian Sabelo Ndlovu-Gatsheni argues, universities function as “sites for reproduction of coloniality” [18]. The concept of coloniality, as established by Peruvian sociologist Aníbal Quijano [21] and Argentine decolonial thinker Walter Mignolo [22], is understood as the enduring colonial structures in epistemology, politics and socioeconomics that persist after the formal end of colonialism [18]. Ndlovu-Gatsheni, in the context of African universities, particularly points to the coloniality of knowledge, expressed in the dominance of Western systems of knowledge and thinking at African universities and the corresponding devaluation of community and Indigenous knowledge systems [18].

Planetary health scholars (Redvers et al. [23], Prah et al. [24]) increasingly recognise that the Anthropocene challenges including the triple planetary crisis are rooted in colonial and capitalist worldviews, and call for critical reflection on power dynamics and the dominance of Western knowledge systems both in society and within planetary health scholarship.

Accordingly, we critically analysed the academia-community relations in the data and reflect on these power dynamics in the discussion, informed primarily by the work of Ndlovu-Gatsheni and the concept of “coloniality” on which he builds [18].

Conducting this critical analysis requires us to be transparent about our own positionality. The research team comprised members from Eastern Africa, Germany and the UK, embedded in an international partnership project (SOPHEA). As academics we are ourselves situated within the knowledge hierarchies we seek to analyse. The research design, interviews and analysis involved researchers from Germany, Tanzania, and Kenya. However, the White, German first author (FE) conducted a substantial part of the analysis and interpretation presented in this paper as a part of his doctoral thesis, enabled in part by greater access to the time and resources for this work. He used reflective journaling and peer debriefing to critically examine how his positionality may have shaped the interpretation of the data. The interpretative claims were consistently discussed with the Eastern African co-authors.

### Ethics approval

Ethical approval was granted from CUHAS/BMC Research & Ethical Committee (file number CREC/874/2024) and a waiver for ethical clearance was granted from the University Hospital of Würzburg (file number 20240920-01).

All participants were provided with study information sheets (S4) and provided written informed consent prior to the interview (S5). At the beginning of the interviews, FE briefly explained the study design and structure of the interview and offered room to clarify open questions, then additional verbal consent was obtained for the interviews.

## Results

In total, we conducted 26 interviews. The interviews lasted between 25 and 50 minutes. No participants dropped out.

### Participant characteristics

Participants’ sociodemographic characteristics are summarised in Table 1. The sample was gender balanced and diverse in terms of disciplinary background and career stage. Most of the participants were affiliated with one of the Eastern African SOPHEA partner universities University of Eldoret, and Kenya and CUHAS, Tanzania. A few participants were affiliated with four further universities in Eastern Africa and one to a US-based university.

**Table 1.**
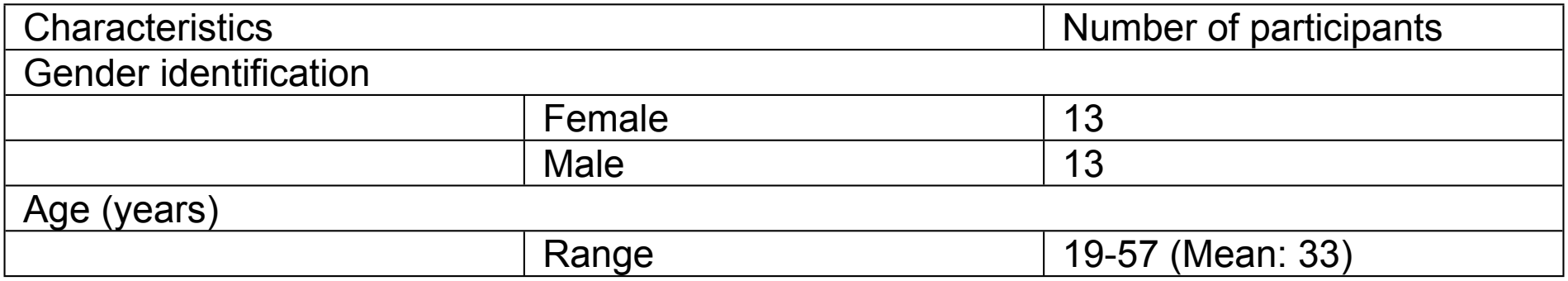
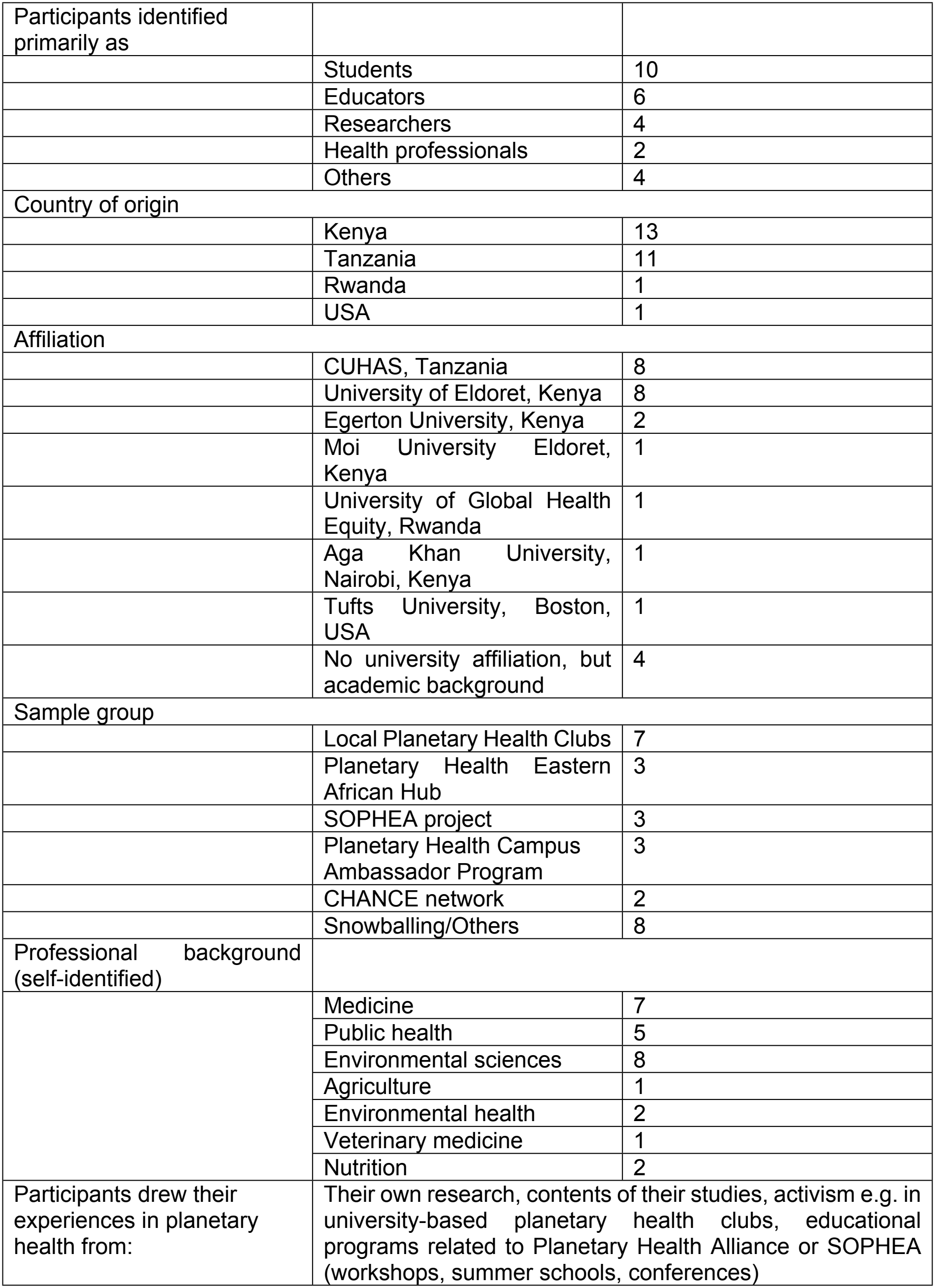
Study participants’ sociodemographic characteristics.

| Characteristics |  | Number of participants |
|---|---|---|
| Gender identification |  |  |
|  | Female | 13 |
|  | Male | 13 |
| Age (years) |  |  |
|  | Range | 19-57 (Mean: 33) |
| Participants identified primarily as |  |  |
|  | Students | 10 |
|  | Educators | 6 |
|  | Researchers | 4 |
|  | Health professionals | 2 |
|  | Others | 4 |
| Country of origin |  |  |
|  | Kenya | 13 |
|  | Tanzania | 11 |
|  | Rwanda | 1 |
|  | USA | 1 |
| Affiliation |  |  |
|  | CUHAS, Tanzania | 8 |
|  | University of Eldoret, Kenya | 8 |
|  | Egerton University, Kenya | 2 |
|  | Moi University Eldoret, Kenya | 1 |
|  | University of Global Health Equity, Rwanda | 1 |
|  | Aga Khan University, Nairobi, Kenya | 1 |
|  | Tufts University, Boston, USA | 1 |
|  | No university affiliation, but academic background | 4 |
| Sample group |  |  |
|  | Local Planetary Health Clubs | 7 |
|  | Planetary Health Eastern African Hub | 3 |
|  | SOPHEA project | 3 |
|  | Planetary Health Campus Ambassador Program | 3 |
|  | CHANCE network | 2 |
|  | Snowballing/Others | 8 |
| Professional background (self-identified) |  |  |
|  | Medicine | 7 |
|  | Public health | 5 |
|  | Environmental sciences | 8 |
|  | Agriculture | 1 |
|  | Environmental health | 2 |
|  | Veterinary medicine | 1 |
|  | Nutrition | 2 |
| Participants drew their experiences in planetary health from: | Their own research, contents of their studies, activism e.g. in university-based planetary health clubs, educational programs related to Planetary Health Alliance or SOPHEA (workshops, summer schools, conferences) |  |

In the semantic thematic analysis, five themes were identified (S6): (1) universities as hubs for transformation (education, research, student agency), (2) the central role and power of communities (as particularly affected people and actors for change), (3) from planetary health awareness to planetary health literacy (creating society-wide awareness for planetary health), (4) trans-sectoral knowledge exchange and collaboration (by involving diverse stakeholders) and (5) the power of policy and governance (government prioritisation of planetary health , investments, action plans).

We first report Themes 1 and 2, which capture two poles of the academia-community relation: participants’ priorities for university-based planetary health research, education and action, and the role they ascribe to communities. We then present the second, latent-level analysis of the power relations and underlying assumptions in the academics’ accounts of communities (Fig 4). Illustrative quotations (Q1-Q88) are provided in S7; Themes 3 to 5 are summarised in S6 and will be reported elsewhere.

### Universities as hubs for transformation (education, research, student agency)

The study participants viewed their universities as central places to foster planetary health education, research, activism and advocacy in the region. Fig 2 provides an overview over some of the most important priorities for planetary health promotion at universities identified from the interviews.

**Fig 1.**
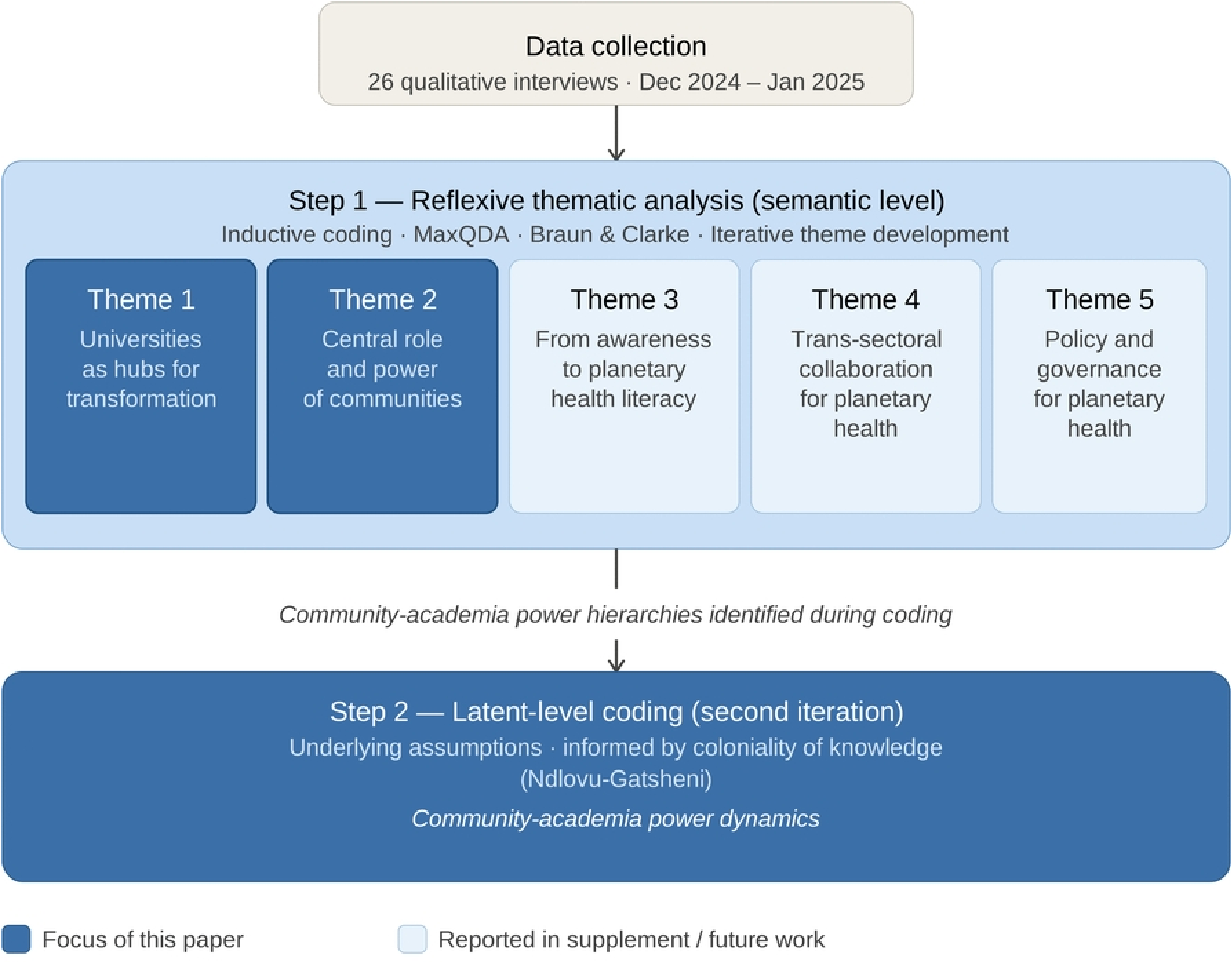
The two-step-approach of data analysis. This paper mainly reports of the themes one and two identified by semantic coding, and of the results of the latent coding focusing on community-academia power hierarchies.

**Fig 2.**
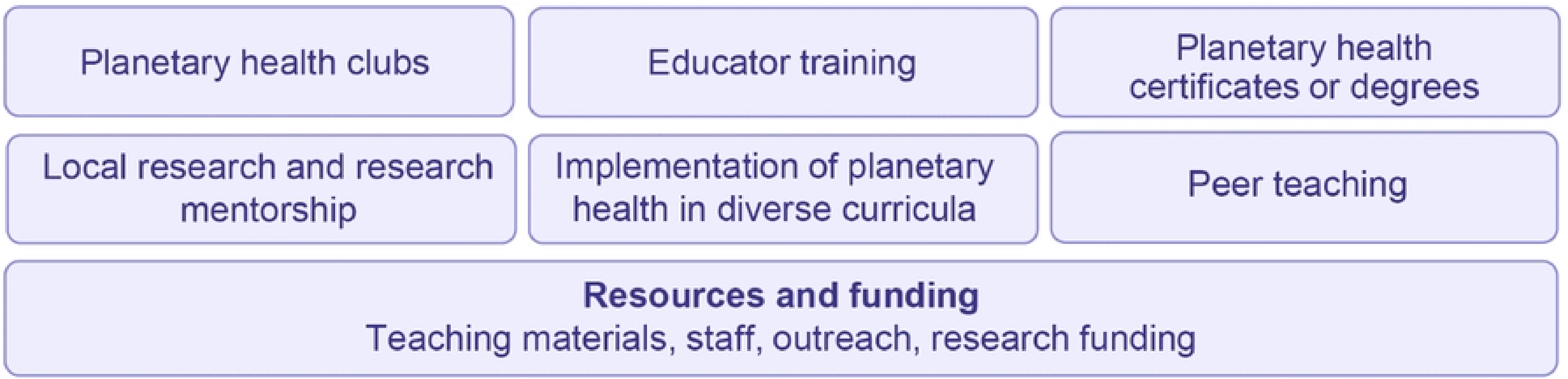
Pathways to planetary health promotion. Illustrative examples of study participants’ priorities for planetary health promotion at universities in Eastern Africa

The interviewees elaborated on different ways to promote formal, academic education at universities and perceived a knowledge gap on planetary health among university staff and students (Q1). Their proposals for closing this gap spanned a spectrum from immediately feasible interventions to more structural, long-term reforms of university education.

> *“We can start from the basic […] of just having a planetary health Wednesday afternoon, where students come to discuss issues on planetary health in like seminars, and workshops. […] And then we can introduce it as a subunit within our teaching curriculum. […] And then as we advance, […] we should get to the point where we have developed a whole bachelor’s degree course on planetary health.” (Q2)*

Participants proposed that, in the short-term, educational interventions on planetary health could start small scale, for example with “*at least 15-20 minutes learning about planetary health*” a week for students (Q3). Participants prioritised training focal staff at their institutions, who could then conduct peer-to-peer teaching on planetary health related topics (Q4, 5). Many students wished for regular formal education on planetary health in their universities, e.g. in workshops, seminars or lectures (Q2) and, in the longer term, all students and many educators favoured an implementation of planetary health topics in various university curricula (Q6, Q2). Others thought even further and hoped for “*planetary health degrees, masters, PhDs allowing people to build their knowledge and get certificates*” (Q6). Across this spectrum, however, participants consistently noted that implementation depends on central institutions such as the Ministry of Education e.g. for change of curricula, on planetary health being recognised as a policy priority (Q7, Q8) and on funding for staff and sufficient teaching materials (Q9). Nevertheless, many students and educators reported of already having initiated workshops, awareness campaigns, and peer-to-peer teaching.

Among the proposed strategies, student-led planetary health clubs emerged as a particularly effective and actionable model, which could translate planetary health knowledge into peer education, community outreach and local action. Such clubs were established at the university CUHAS in Tanzania, and at both the University of Eldoret and Egerton University in Kenya, as part of the SOPHEA project. Members of the clubs are mainly medical students (at CUHAS) and students of environmental health, environmental sciences, teaching and others (at University of Eldoret). Reported activities ranged from peer-to-peer planetary health lessons at universities and schools to clean-ups, tree-planting events and awareness campaigns to nation-wide advocacy via student networks (Figure 3).

**Fig 3.**
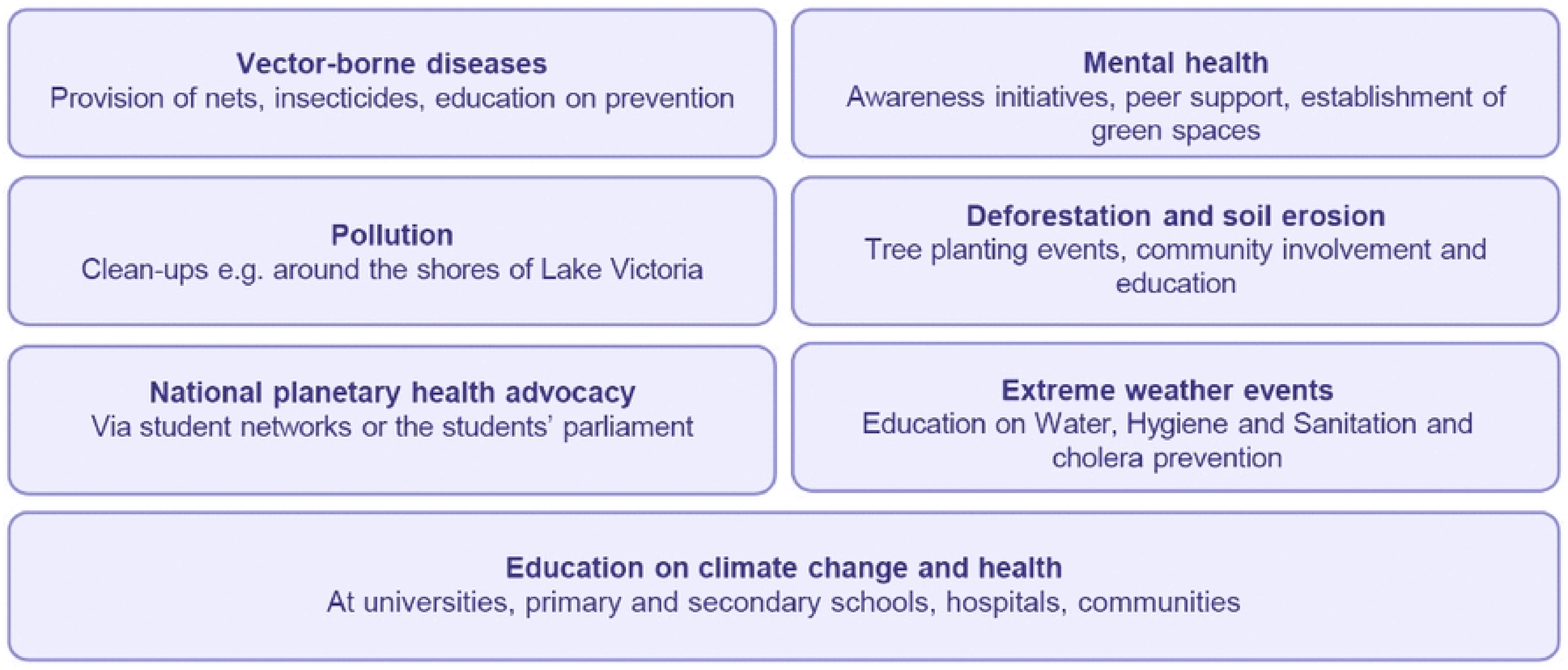
Planetary health clubs’ activities. Illustrative examples of the student-led planetary health clubs’ activities in response to perceived planetary health impacts (Q10-Q14)

**Fig 4.**
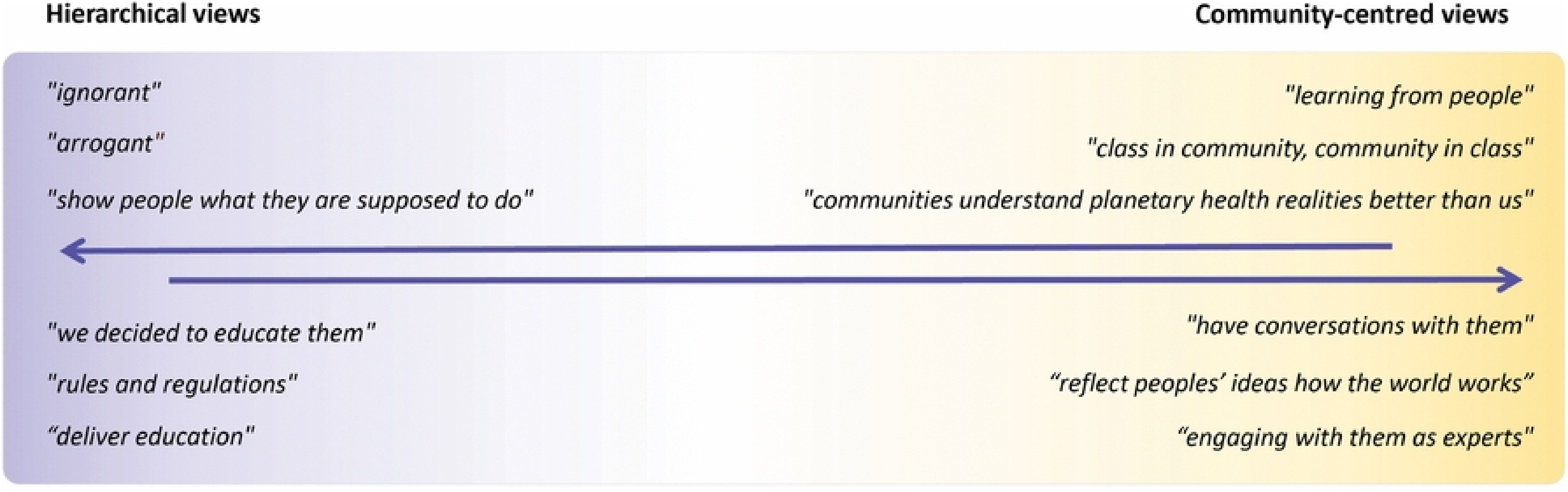
Participants’ accounts for communities in the context planetary health. The quotations in the figure illustrate the interview participants’ perceptions of the role of communities in planetary health, revealing a tension between hierarchical and community-centred that recurred throughout the interviews and throughout the main interview topics of planetary health research, education and action. (Q62-68)

**Fig 4.**
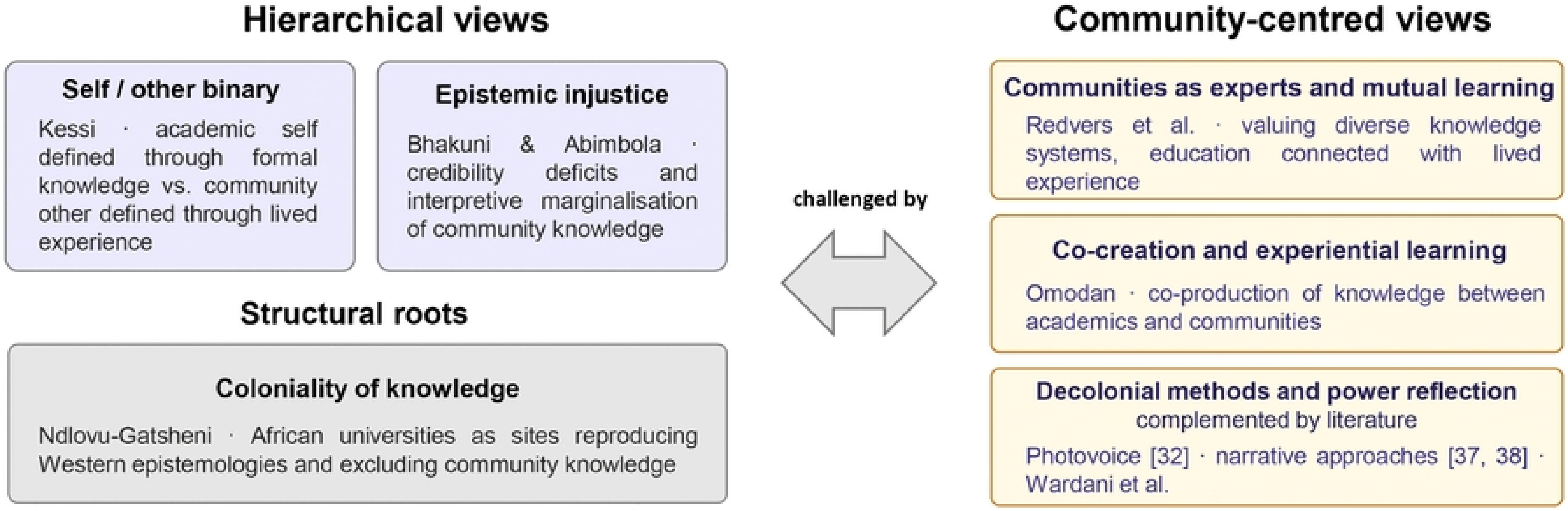
Structural explanations of the hierarchical perspectives on communities present in the data and the perspectives and approaches challenging them.

Beyond the educational function of the planetary health clubs, students mentioned that, through their activities, they felt empowered and were seen as role models. A student recalled their activities during a cholera outbreak caused by flooding in Mwanza:

> *“When the cholera outbreak took place, the whole university was looking towards what are the planetary health club doing. And it was a nice spotlight that as a club we can offer this, so […] we decided to go to the community to offer education, to educate them. We also started doing campaigns, talking to people to wash their hands.”* (Q11)

Several participants described efforts to expand this model to other universities and schools (Q15, Q16) and, in one case, into a new club for clinicians founded after graduation (Q17). Many students wished for more support for these planetary health clubs, e.g through funding for transport, food and materials for initiatives (Q18, 19).

Participants also positioned universities as key sites for planetary health research but identified both knowledge-related and structural barriers limiting this potential. Many reported a knowledge gap among researchers at their universities regarding the intersection of climate change, environment and health (Q20-22) noting, as one researcher did, “*it is going to be difficult even to carry out research when you [do] not understand yourself what is the problem*” (Q20). The interviewees proposed diverse strategies to raise interest in and knowledge on planetary health related research Among these are education events on planetary health for researchers, mentorship programs for students and researchers interested in planetary health topics, and stronger supervisory support, e.g. to support students when choosing planetary health-related topics for their compulsory final-year research. (Q23-36)

Beyond this knowledge gap, participants repeatedly pointed to structural barriers to research in Eastern Africa, particularly stressing a lack of funding and mentorship (Q38, Q39). One researcher perceived a lack of funds for student research as global inequity (Q37, Q40).

> “*Fundings are the challenges, and also knowledge on how to conduct [research]”* (Q21) *“Research has been done […] in the Global North. But in Africa, especially Kenya, we do not have funding that can be able to be given to some student to carry out research.”* (Q40)

### The central role of communities in planetary health research, education and action

Most of the interviewees highlighted the importance of extending planetary health research, education and action beyond the confines of academia to actively involve “communities” from across Eastern Africa. As the concept of “community” is varyingly interpreted across contexts [25] and carries with it power implications [26], the participants‘ views of communities will be analysed critically in the following sections.

Interviewees tended to frame communities as culturally and contextually diverse groups (Q41-45) with lower educational and economic status (than themselves as academics) (Q46-48). They conceived of communities as those living in rural areas, typically socially marginalised (Q49, 50) and particularly affected by planetary health impacts, for example due to weaker infrastructure, fewer resources to cope or dependence on climate-sensitive livelihoods like agriculture (Q51). According to the interviewees, vulnerabilities, needs and experienced impacts on planetary health differ considerably across the varied planetary health realities of, for instance, urbanised contexts and pastoralist communities (Q52-59). The following quotations illustrate some of these perceptions:

> “*There are communities that are doing well, and there are communities that are doing really bad, the communities of northeastern Kenya they are really struggling with issues of food production and the climate, we see whenever there is drought, they are the worst hit part, when there are floods, they are the worst hit part in Kenya*” (Q43)
>
> “*We will address this issue for those people who don’t know how to read and write […] Because this counts for a large part of the community which has been forgotten.”* (Q48)
>
> “*Reach to the marginalised communities on the lower level*” (Q50)
>
> “*Look into the most vulnerable and isolated affected communities*” (Q59)

### Distancing, hierarchies and community-centring: tensions in the perceptions of the role of communities in planetary health

Yet alongside the emphasis on the central role of communities, different power dynamics within community-academia relationships became apparent in the interviewed academics’ views of the concrete roles they saw for communities in planetary health research, education and action.

All interviewees were university-educated or academically affiliated who spoke about communities while simultaneously positioning themselves outside of these, frequently using “they” when referring to communities.

Beyond this distancing, throughout the interviews and the main areas of the study, participants’ views on communities spanned a spectrum from hierarchical to community centred views. This spectrum is displayed and illustrated with quotations in Fig. 4. Additionally, a smaller number held negative views on communities, e.g. stating they were the ones “interacting [with] and destroying the environment” (Q68).

### Academia-community-relation in planetary health research

In the area of research, many participants expressed community-centred views, arguing for valuing knowledge of community members, conducting research collaboratively, and positioning researchers as learners.

A researcher from Tanzania engaged in topics of water, sanitation and hygiene used the example of the Indigenous Hadzabe peoples (Northern Tanzania) to illustrate the importance of genuinely including communities in planetary health research, while critiquing its currently predominantly academic focus:

> *“Most of the researchers of the climate change, they are mostly in an academic level. So, they don’t explore community living and […] the issues of [the] cultural aspect, the issue of diversity. […] Because we have people living quite different from others. Because here in Tanzania, we have the people, Hadzabe. They don’t construct house[s]. They only dig holes and stay […] in the holes. […] So, with these people with their cultural aspects, we need this research, which will address those diversities.” (Q70)*

The views expressed in other interviews complement this perspective. One participant remarked that, in relation to planetary health research, community members often wondered: “*what do those people [the researchers] want, they ask us questions, then they disappear*” (Q71), describing an extractive style of research. He contrasted such approaches with participatory approaches, which for instance positioned researchers as learners. A master’s student in Environmental Health argued accordingly:

> *“Communities have different ways of understanding and, honestly, they understand the planetary health contextual realities better than us. So, bringing them [to] the table and learn[ing] from them as key stakeholders is really important.“* (Q72)

He added that planetary health research should “*bring real stories from the ground, kind of learning from people*” (Q88). This view is backed by an American researcher with experience from climate-related research projects with pastoralists in the Turkana region:

> *“‘Participatory’ is not when you are just extracting information from people, that’s like the lowest level. ‘Participatory’ means actually engaging with them as experts in their own way and how do we identify challenges and solve them together.“* (Q73)

While many participants’ views remained vague on how such participatory research could be realised in practice, he proposed a concrete method by mentioning Fuzzy Cognitive Mapping, a research approach that would reflect “*people’s ideas about how the world works*” (Q74).

A lecturer from Kenya illustrated her understanding of participatory and context specific research in planetary health with an example from her experiences in an interventional research project:

> *“One of the interventions […] was building toilets. Maasais don’t use toilets; they do open defecation. So, the toilets are there, but they still do open defecation. […] So, go to the community, analyse the needs, be one of them, live there and understand their needs and try to solve it from within. Don’t come with external solutions for internal problems.”* (Q75)

While this statement emphasises engagement with communities, researchers nevertheless remain the primary actors, the “experts”, who identify problems, acquire understanding, and ultimately “solve” the identified problems. This reveals a tension with the understanding of participatory research expressed in the quotations above, which position researchers primarily as learners rather than experts.

### Academia-community-relation in planetary health education

A similar tension became particularly clear in the views around community education in the context of planetary health, articulated in the transfer of academically produced knowledge on the one hand, and the co-production of knowledge with communities on the other.

A medical student described their planetary health club’s approaches as: “*we decided to go to the community to offer education, to educate them*“ (Q76), positioning community members primarily as recipients of knowledge and formally educated academics as those legitimately holding and reproducing it, and the ones with the power to decide who would need education when.

A similar hierarchisation is also reflected in participants’ understanding of the role of local leaders (community leaders, village leaders, traditional healers or religious leaders). Many interviewees saw these as important stakeholders to promote planetary health as they are “*interacting with the local community, and they think on their different norms and backgrounds, they can have common language*” (Q77) and are “*understanding what is needed*” (Q77).

A medical student noted:

> *“A lot of people are might not be trusting or believing educated people, they might be believing local leaders and traditional healers. So we can use them to deliver education to the people.” (Q78)*

This view again creates a differentiation between people who are seen as formally and legitimately educated and those who are seen as uneducated, and positions local leaders not as co-producers of knowledge, but as means to transfer knowledge without the opportunity to contribute with their own knowledge and perspectives. Accordingly, for another interviewee, engaging communities meant “*going out to the community and showing people what they are supposed to do”* (Q62).

Other participants challenged these hierarchies and proposed ways to develop more reciprocal forms of planetary health education. A lecturer stated:

> *“Let them be the ones identifying their needs. You don’t come and say ‘I feel you need to learn about climate change. I am coming to you with education and educating you’”* (Q79)

She proposed “going to the grassroot, have conversations with them” (Q80) prior to doing educational campaigns. Another interviewee proposed a model of “community in class or class in the community” (Q81) to foster mutual learning between academics and communities.

### Academia-community-relation in planetary health action

In the area of community action, the same underlying tension and power dynamics showed in a third form: between top-down approaches in which external actors define planetary health action, and community-led approaches in which communities themselves can set the agenda. A planetary health advocate from PHEAH emphasised community leadership, participation and locally driven decision-making. As a worked example he highlighted the FLLoCA (Financing Locally Led Climate Action) programme, a Government of Kenya programme supported by the World Bank, aiming at empowering communities to plan and implement their own climate solutions [27]. According to the interviewee, through this project “*communities now have a chance to dictate or have a say about some projects that are done within the society*“ (Q83). He described this project as “*the first time we don’t have a top-down approach on managing climate change*” (Q84) and emphasised the importance of community experiences and knowledge:

> *“Now we have an opportunity where communities are at the forefront, they are saying I experienced this, and I need this. So, you see there is a difference in approach. It is creating an active nature in communities and how they handle climate change. And this is the same thing where planetary health needs to be.”* (Q84)

In contrast to these community-led and empowering approaches, other participants described community action in more directive terms. Communities might be “*ignorant*” (Q85) or “*arrogant and not be able to follow what you are telling them for the good of their future and their children*” (Q86) and therefore required “*rules and regulations*” (Q87) to protect the environment.

Across the three areas, research, education and action, a consistent tension emerged between hierarchical and community-centred conceptualisations of communities, their role in planetary health, and their relationship with academic stakeholders. This tension is particularly important given the participants’ prior prioritisation of academia to foster planetary health in Eastern Africa. The tension and its structural roots are examined in the discussion below.

## Discussion

The study captured perspectives from academic stakeholders across diverse disciplines, career stages and institutions in Eastern Africa reflecting the interdisciplinarity of planetary health engagement in the region. Our findings identify several pathways for strengthening planetary health education, research and action at universities in Eastern Africa and at the same time reveal power relations formed by the interviewed academics’ perceptions of the role of communities in planetary health promotion.

The priorities for university-based planetary health promotion such as student engagement, peer education, capacity building and dedicated planetary health courses and curricula that many interviewees expressed, align closely with the strategic objectives of the PHA. The planetary health Roadmap and Action Plan proposes curriculum reform, faculty development, experiential learning and student leadership and agency as crucial practical measures to promote planetary health education [10]. All of these were prioritised or - in form of planetary health clubs, engaged staff, workshops - already initiated at the participants’ institutions. Particularly the interviewed students and many staff from the included universities expressed high motivation to engage with planetary health and advance it in the region. This motivation along with the wish for curricular inclusion of planetary health and staff training is similarly reflected across other African countries, for example in a recently published survey of higher education representatives from several African countries, including Tanzania and Kenya [9]. The central role the interviewees saw for student engagement, aligns with evidence from universities in the US, Australia and Malaysia that shows student success in setting foundations for planetary health education at their universities [28] and advocating for planetary health beyond their universities [29]; involvement of students in planetary health education implementation, including curricula design, has been shown to improve the quality of planetary health education [11,30]. The survey of African higher education representatives mentioned above did not identify student engagement as a priority, suggesting that when students are not included in planetary health discussions, their agency risks being overlooked [9].

The literature gap in planetary health research from African countries outlined in the introduction [14] was actively experienced by our study participants and attributed to structural barriers such as insufficient funding and limited mentoring but also lack of knowledge on planetary health among Eastern African researchers. Overall, the participants strongly highlighted the need for increased funding for planetary health clubs, education and research, stressing that the impact of planetary health initiatives and student engagement stayed limited without corresponding investments in personnel, funding for research or students’ clubs.

While the participants perspectives were largely congruent when it came to fostering planetary health within academia, they began to diverge when pointing to community-related education, research and action, as illustrated in Fig. 4. The perceptions of communities varied between hierarchical and community-centred, mainly manifesting in the position afforded to communities in relation to academics and the distribution of epistemic power [31]. This became evident in the academics’ subtle distancing from communities, construction of hierarchies of education between academics perceived as educated and communities perceived as uneducated, or, on the other side of the spectrum, valuing of community knowledge, and positioning communities as co-producers of knowledge and researchers as learners.

Some of the structural roots behind these tensions will be outlined in the following. An overview is displayed in Figure 5.

Kessi identifies the construction of a differentiation between “educated” self and “uneducated” other as central to how “Westernised” academia and academics produce epistemic hierarchies that lead to discrimination and oppression [32]. For Bhakuni & Abimbola, epistemic hierarchies and with it epistemic injustice manifest (in their case, in global health) in credibility deficits, whereby knowledge produced by communities is systematically afforded less legitimacy, and in interpretive marginalisation, whereby communities are denied the space to interpret their own realities [33]. Both are enacted in some of the hierarchical views emerging in the interviews.

For Ndlovu-Gatsheni such epistemological hierarchies, and with it the exclusion of local knowledge from knowledge production and privileging of Western epistemologies, are a fundamental part of a structural dynamic he conceptualises through the “coloniality of knowledge” [18,21,22]. For him, particularly universities in Africa, as key sites of knowledge production, reproduce colonial hierarchies of knowledge through mechanisms as the ones elaborated above [18].

This becomes of particular importance for the planetary health movement, as, although it emphasises community participation and valuing of community knowledge [7,34], organisations promoting planetary health in Eastern Africa – such as PHEAH, SOPHEA, PHA – are largely based within academic institutions. This is reflected in the central role our study participants attribute to academia in fostering planetary health in Eastern Africa, and is also evident in the strong focus on academia in Filho et al.’s survey on planetary health education in Africa [9].

Against the backdrop of the mechanisms of hierarchisation represented in our data that perpetuate the coloniality of knowledge through academia alongside a predominantly academic orientation of planetary health in the region, there is a risk of excluding community knowledge from planetary health research, education and action, and reproducing colonial knowledge hierarchies, even among academics who simultaneously advocate for community-centred approaches to planetary health.

Alongside and in tension with the patterns identified above, many participants also articulated approaches that can challenge colonial epistemologies, many positioning community members as experts in their contextual reality, proposing community-centring research methods [35] and emphasising mutual learning. These approaches address what Redvers et al. see as ways to challenge power hierarchies around higher learning institutions: through “actively seek[ing] and value[ing] diverse contributions made by other traditional and contemporary systems of knowledge” [23] and advocating for education connected with contextual lived experiences of communities, which, for Redvers, is crucial for planetary health advocacy. Accordingly, Omodan proposes practical strategies for addressing power dynamics to decolonise academia [36]. Among them are community-based and experiential learning opportunities and co-creation of knowledge between academics and communities, which in varying forms are reflected in our participants’ views, particularly regarding planetary health research. Complementarily, concrete decolonial methodological approaches could include photovoice projects [32] as an explicitly decolonial practice, enabling community members to document and reflect on their own realities through visual methods and positioning them as producers rather than objects of knowledge, or narrative approaches that treat storytelling and lived experience as legitimate epistemic material [37,38], which e.g. produced rich insights in an Indigenous consensus perspective on planetary health [39].

Regarding planetary health action, the climate adaptation programme FLLoCA was associated with community participation and epistemic empowerment. However, Mulwa et al. critique the programme for primarily decentralising responsibility for climate adaptation, while financial authority remains centralised at national and international levels, thereby limiting the capacity for timely and context-specific action [40]. This highlights the broader landscape of intersecting powers and interests within which planetary health research, education and action are embedded, with academia-community relations as one important dimension. In line with this, participants also advocated for the involvement of other civil society stakeholders, such as NGOs and local community leaders, as well as for government investment and policy reform, as reflected in themes 3-5 (for details, see S6). Constant reflection on power dynamics is therefore crucial, not only to address the hierarchies that emerged between communities and academia in our interviews, but also to acknowledge and challenge the broader power structures shaping planetary health advocacy and action [41].

## Strengths and limitations

Participants from CUHAS and University of Eldoret were overrepresented due to their accessibility through the SOPHEA network and the planetary health clubs, and recruitment through planetary health networks and snowball sampling introduces selection bias. The strong representation of students and university-affiliated actors may have led to an overestimation of the role of academic institutions in fostering planetary health. However, this focus also enabled a critical analysis of community-academia power relations beyond descriptive analysis, enabled by the latent coding informed by Ndlovu-Gatsheni [18]. Additionally, the hierarchies described are academics’ perceptions of communities, and community perspectives may differ.

Research team members were themselves invested in promoting planetary health in the region, potentially influencing recruitment and interview dynamics. Moreover, SOPHEA served as funding organisation and, together with PHA and PHEAH, provides career opportunities, which may have contributed to social desirability bias. Finally, as PHA and SOPHEA had initiated educational programmes in the region prior to the study, participants’ priorities may partly reflect the orientation of these initiatives. To mitigate these and the aforementioned biases, the first author employed reflexive journaling throughout data collection and analysis process, and peer debriefing was conducted regularly. Deliberate efforts were made to include participants beyond these networks.

## Conclusion

The study identified institutional education and research as central priorities for planetary health in Eastern Africa, with universities as key sites for capacity building, curricula development and, particularly, student-led advocacy. However, participants perceived that planetary health research, education and action depended on funding for research, personnel, student-led clubs and educational materials.

The interviewed academics saw climate-affected, marginalised communities as central stakeholders for planetary health research, education and action in Eastern Africa. We found that some participants reproduced hierarchies between academia and communities, rooted, as we argue, in the coloniality of knowledge embedded in Eastern African universities, while many others simultaneously articulated views that challenge this coloniality. Given the current predominantly academic orientation of planetary health in the region we call for deliberately fostering the decolonial approaches present in our data. Concrete options for universities in the region could be co-designing curricula and research with communities, recognising community and Indigenous knowledge holders as co-educators and paying them, and funding community-led initiatives.

Further research needs to explore academia-community relationships in planetary health related initiatives, and community perspectives and community knowledge should be foregrounded.

## Data Availability

The data used for the analysis is included with the submission as a supplementary file (S7, S8), containing selected excerpts from the interview transcripts and illustrative quotations relevant to the themes discussed in the article. The full interview transcripts cannot be made publicly available due to ethical considerations relating to participant confidentiality and the risk of indirect identification.

## Acknowledgements

We thank all participants for sharing their time, experiences and perspectives with us.

## Generative AI disclosure

During the preparation of this manuscript, the authors used generative AI to improve language clarity and readability. AI tools were used to support the design and formatting of the figures 1-5. The authors reviewed and edited all AI-assisted text and figures and take full responsibility for the accuracy, integrity, and final content of the manuscript. No AI tool was used to generate, analyse, or interpret the study data.

## Supporting Information

S1 Interview Guide

S2 COREQ Guideline

S3 Invitation Letter

S4 Information Letter

S5 Consent Form

S6 Themes

S7 Illustrative Quotations

